# Low likelihood smallpox became endemic in Australia following initial epidemic in 1789

**DOI:** 10.64898/2026.12.09.26370028

**Authors:** Matthew C. Nitschke, Alan N. Williams, Shane D. Ingrey, Billy Griffiths, Nicholas Pitt, Paul Irish, Lynette Russell, Sean Ulm, Kirsty Beller, Ian J. McNiven, Frédérik Saltré, Alistair Paterson, Dawn A. Lewis, Corey J. A. Bradshaw

## Abstract

Smallpox (variola) appeared in Sydney in 1789 and rapidly spread among Indigenous populations, but whether the disease became endemic in Australia remains uncertain. This uncertainty complicates understanding the scale, duration, demographic consequences, and long-term epidemiological legacy of the disease, including its relationship to later outbreaks recorded in the 1830s and 1860s. Using demographic estimates for late 18 ^th^-century populations and known features of smallpox transmission, we simulated introduction, regional spread, total mortality, epidemic duration, and the probability that an initial outbreak would either fade out or persist in the Indigenous community. Our results indicate that although widespread and severe epidemics in south-eastern Australia are plausible, sustained endemic transmission is not. Under realistic assumptions, epidemics either fade out rapidly or persist for a median of approximately 8 years following an initial exposure. These findings constrain the possible geographic reach, duration, and demographic impact of the 1789 epidemic and suggest that later 19 ^th^-Century outbreaks likely resulted from separate introductions rather than ongoing endemic circulation. The results also indicate that large parts of western, northern, and central Australia were unlikely to have been affected directly by the initial epidemic, supporting interpretations that some early ethnographic observations from these regions more robustly reflect Indigenous socio-economic and ceremonial lifeways prior to substantial colonial disruption. More broadly, our results suggest that smallpox was unlikely to have driven sustained Indigenous population decline between ∼1800 and 1830, emphasising the importance of frontier and structural violence in explaining demographic change during this period.

**Significance Statement:** Whether smallpox became endemic in Australia following the devastating epidemic of 1789 has long been debated, with important implications for understanding Indigenous population decline. Using mathematical models informed by historical population estimates and patterns of human movement, we demonstrate that sustained transmission was unlikely, even under extensive population connectivity. Subsequent epidemics in the 1830s and 1860s therefore likely required independent introductions, raising questions about the adequacy of measures taken by colonial authorities to prevent renewed exposure as European settlement expanded. Our findings underscore the importance of recognising the combined consequences of introduced diseases, frontier and structural violence, and the broader disruption of Indigenous societies in explaining historical demographic change.

## 1 Introduction

Although several diseases affected Indigenous peoples in Australia following colonial invasion, the appearance of smallpox (variola) in early 1789 had severe demographic and cultural consequences. Early colonial observers described bodies of Aboriginal people floating in Sydney Harbour and a temporary abandonment of some areas [1]. Indeed, recent re-analysis by Nitschke et al. [2] suggests that more than 220,000 people could have died as a result of the epidemic. Following the 1789 epidemic, there is little reference to the virus until well into the 19th Century. Historians document widespread reports of smallpox in two distinct epidemic waves, one that began in 1829, with most reports concentrated in the central-west region of New South Wales, west and northwest of present-day Sydney; and a second that points to an epidemic emerging in Western Australia in 1865 [3, 4, 5]. The precise chronology of both outbreaks remains the subject of ongoing debate.

Central to this discussion is the question of whether smallpox became endemic in Australia following the 1789 epidemic [6, 7, 8, 9], which therefore could have been the source of the two later outbreaks, or whether subsequent outbreaks resulted from later external introductions [5, 4, 10]. In those regions outside of the initial outbreak’s ravages, socio-economic and ceremonial activities could have persisted with comparatively limited disruption ahead of the expanding frontier, contrary to assumptions often made in historical interpretations. This has important implications for the extent to which early ethnographic observations reflect cultural practices, social structures, and lifeways prior to substantial colonial transformation [11]. However, if the disease became endemic, there is some potential that further infection and outbreaks later in the 18^th^ or 19^th^ centuries extended beyond south-eastern Australia, and resulted in adverse but undocumented impacts to the wider Indigenous community and their lifeways.

Historical evidence alone provides limited insight into the epidemiological dynamics of smallpox in Australia. Contemporary reports are often fragmentary, geographically constrained, and frequently based on retrospective observations, such as physical scarring or oral accounts of past illness that occurred years in the past and/or at a different location to the observation. Many accounts were also recorded indirectly through colonial observers or intermediaries, further complicating attempts to reconstruct the timing and scale of outbreaks. In addition, many observers were not medically trained, and these records could have been misconstrued as other diseases that were also common during the early colonial period. As a result, it is difficult to determine whether reported cases represent the continuation of a single epidemic, the persistence of endemic disease, or multiple, separate introductions occurring over time. Smallpox transmission depends strongly on host population density, spatial connectivity, and rates of demographic turnover [12, 2]. Evaluating these possibilities requires a quantitative framework that can incorporate plausible demographic and mobility patterns for Indigenous Australia in the late 18 ^th^ and early 19 ^th^ centuries.

Here we use a spatially explicit epidemiological model to examine whether smallpox introduced into Australia in 1789 could have persisted through endemic transmission and whether later reported epidemics could represent the continuation of that initial outbreak. Using demographic estimates for Aboriginal population size and distribution [13] and a network of interactions between language groups [2], we simulated the spread of smallpox infection across the continent under a range of plausible conditions. Specifically, we assessed (*i*) whether the demographic structure of Indigenous Australia could sustain endemic smallpox transmission, (*ii*) the likely duration of epidemics following introduction, (*iii*) the potential geographic spread of the 1789 outbreak, and (*iv*) whether the historically reported epidemics of 1789, the 1830s, and the 1860s can be explained by a single, continuing epidemic, or instead required multiple, independent introductions.

## 2 Historical data

Smallpox reports outside major urban centres were clustered into three distinct groups, suggesting evidence of three separate epidemics. A timeline of main events is shown in Figure 2, which illustrates three distinct groupings of active smallpox observations starting in 1789, 1829, and 1865. Although these three epidemics appear in different parts of the continent, the high inter-connectivity of the Indigenous population provides a mechanism for the rapid spread of disease through established networks of movement and exchange [2, 15]. Terrestrial and marine transport (e.g., via watercraft) could also have enabled prompt movements across south-eastern Australia and its coastline during these periods, so spatially discrete outbreaks were not necessarily an indication of isolated events.

**Figure 1.**
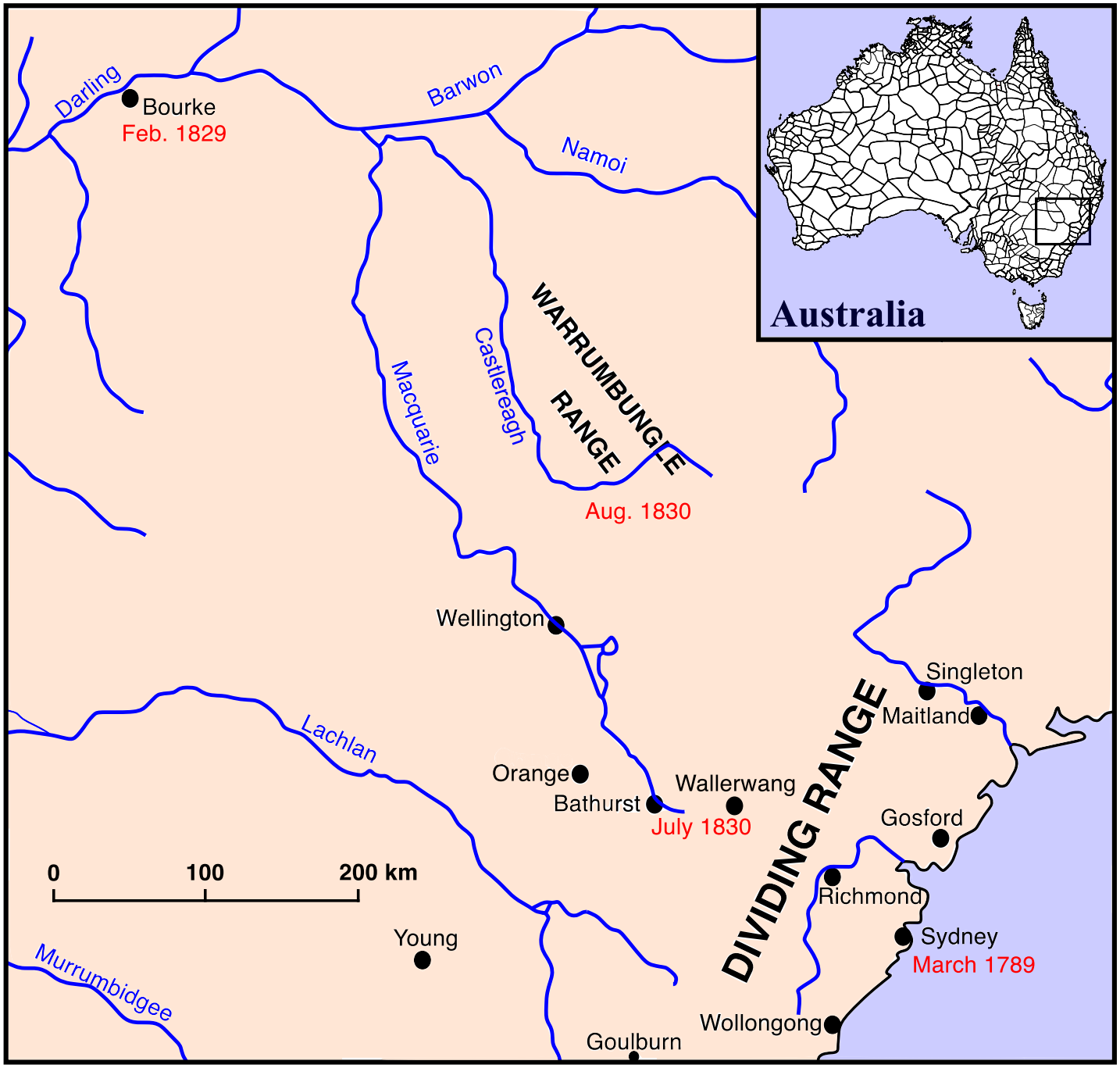
Map of regional New South Wales with colonial settlements dating from the 1830s. A smallpox epidemic was observed beginning in March 1789. The next reports of active smallpox cases did not occur until February 1829 (40 years later) [14]. The next two observations of active smallpox cases occurred between Bathurst and Wallerwang and the Castlereagh River in winter 1830 [10]. In addition to the time delay, a physical distance of *>* 200 km separates these two groups of observations. The dividing range provides a physical boundary, limiting (but not entirely stopping) human movement, and so made it more difficult for the disease to spread naturally toward the northwest.

**Figure 2.**
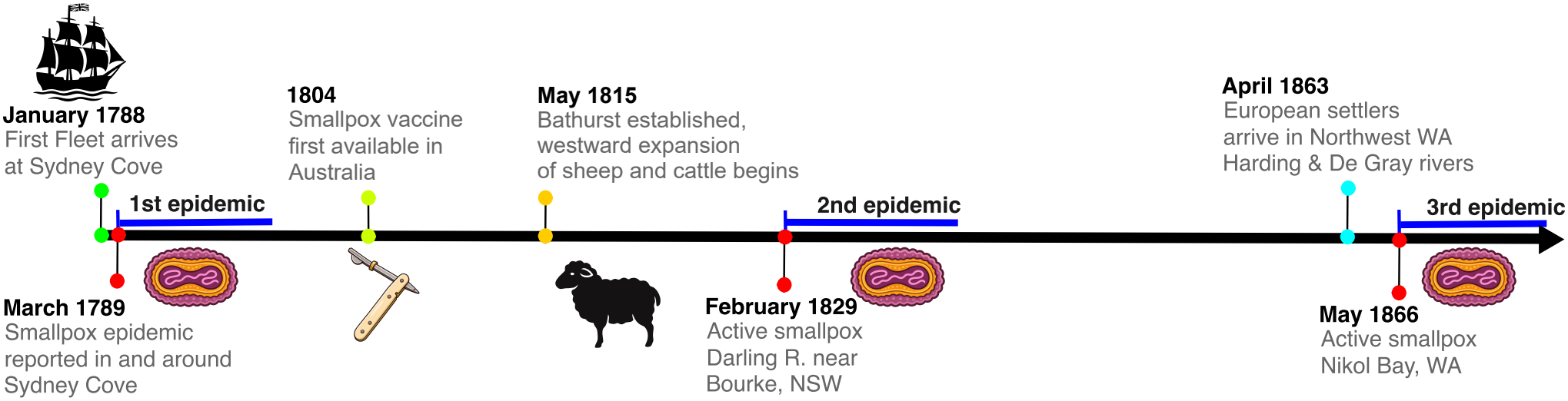
Timeline of historical events relevant to assessing whether smallpox became endemic in Australia [16, 14, 17, 18]. Length is scaled to represent elapsed time between events. Forty years separate the start of the first epidemic and the first reports of active smallpox in 1829. Within a year of European settlement in 1863 along the coast of north-western Australia, smallpox was observed at Nickol Bay (Roebourne and Cossack vicinity) and Port Hedland (De Grey River) [19]

The colonial commentator Edward Curr [7] and several 19 ^th^-century medical practitioners [20, 8, 9] argued that the disease reached endemic status after 1789. As early as 1831, the army surgeon Dr John Mair questioned whether the epidemic represented a recent introduction, observing that it “appears not to be an introduced disease” [10] and citing earlier evidence of smallpox-like scarring among Aboriginal people. Such contemporary observations contributed to later interpretations that smallpox circulated more persistently [6, 21]. However, epidemiological criteria for endemicity require sustained transmission within large, densely settled populations [12], conditions unlikely to have been prevalent in Indigenous Australia in the late 18 ^th^ century. More recent analyses by Campbell [5], Butlin [4], and others [22, 23] have contended that it could not have become endemic. Nevertheless, the question remains unresolved, with recent scholarship continuing to support the possibility that smallpox persisted endemically among Aboriginal populations between major epidemics [3].

Vaccinations against smallpox became available in the colony in 1804 [16], which would have further hindered its endemic status. However, supplies were intermittent and advertised only periodically (e.g., in 1804, 1805, 1809, 1818, and 1826), and there is little evidence that Indigenous people visiting colonial settlements were routinely vaccinated [24]. Indeed, effective vaccination could plausibly have prevented or substantially mitigated the impact of the later epidemics reported in the 1820s–1830s and the 1860s. Recent scholarship has emphasised that Indigenous communities responded actively to epidemics through strategies such as isolation, quarantine, treatment practices, and the selective adoption of vaccination, and that these communities continued to defend their Country after the impact of the epidemic [11] .

## 3 The model

To test these hypotheses, we employed an agent-based model following the framework developed in [2], in which individuals are classified according to their stage of disease progression and move between locations on a grid. The model represents Indigenous Australia as a network of 592 patches corresponding to distinct language and cultural groups derived from [25]. Within each patch, we simulated disease transmission using a standard susceptible – exposed – infectious – removed (S–E–I–R) compartmental structure. Movement between patches represents short-term travel for trade, ceremonial gatherings, and resource use, allowing individuals to interact with neighbouring groups before returning to their home region. Disease transmission occurs locally within patches, while dispersal between patches allows infection to propagate through the network. Full details of the model structure, parametrisation, and sensitivity analysis are in [2], along with a discussion of Tindale’s original maps. We acknowledge that the boundaries and nomenclature used by Tindale is contested [26, 27, 28], but that alternative patch configurations are materially irrelevant in terms of model performance and our conclusions.

We adapted this framework to examine whether smallpox introduced in 1789 could have persisted through endemic transmission or whether later epidemics required additional introductions. Using demographic estimates for Aboriginal populations and plausible mobility patterns between neighbouring groups [13, 29], we simulated the spread of infection across the landscape under various scenarios corresponding to historically reported epidemics. In contrast to [2], which focused primarily on identifying likely points of entry and geographic spread, particularly the possibility of a northern introduction, here we refined the model by imposing stronger distance-dependent restrictions on movement and reducing variability in disease-stage progression. This allows for estimating epidemic duration and assessing demographic conditions required for sustained transmission (see Supplementary Information for a discussion of the refinements). We detail the specific features of the model in the subsections below.

### 3.1 Spatial structure

The baseline spatial structure partitions Australia into 592 Indigenous language groups, first constructed in 1940 by Tindale [30]. Each patch *i* ∈ *{*1, …, *M }* has a resident population *N*_*i*_, spatial coordinates, an effective area *A*_*i*_, and is located in one of 17 geographical regions. An illustration of the grid of patches is in Figure 3. The spatial position of each language group is approximately at the centre of each patch defined by the black edges. Initial patch populations range from 118 to 51,574 with a median of 1,943 and a total population of ∼ 2 million, as in our previous study [2].

**Figure 3.**
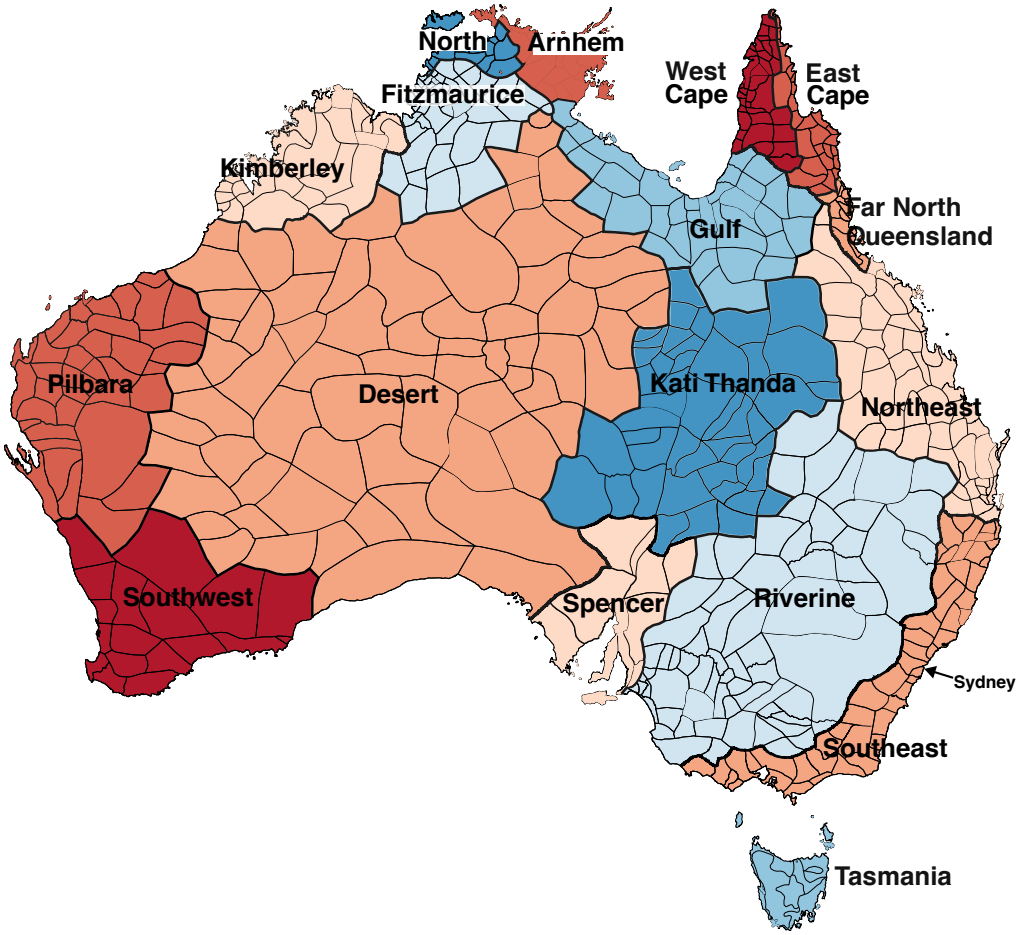
Map of 1788 Australia partitioned into 592 patches corresponding to various Indigenous language and cultural groups. Each patch is defined by a geographical location and estimated resident population. Colours represent geographic regions distinguished by climate and physical landscape. Locations and approximate sizes are from Tindale, 1940 [30]. The Norman Tindale Map of Aboriginal Australia represents Tindale’s attempt to map Aboriginal language groups at the time of colonisation. It is not intended to represent contemporary relationships to land.

At each time step, individuals can move between patches, a process which occurs at a fixed per-capita rate *µ*_*i*_ per time step. Those who move choose among all accessible patches with a given probability distribution *σ*_*i*_, which is determined by the proximity to resources [2]. Following a standard assumption in home-based movement models, individuals must return to their home patch before visiting another patch, doing so at a fixed per-capita rate *ρ* per time step, which is the same for all patches.

### 3.2 Disease transmission

Disease transmission follows the standard compartmental S–E–I–R approach [31]. Individuals in each patch are classified by their disease stage (susceptible, exposed, infectious, or recovered). Transmission occurs within patches according to the number of infectious individuals present at that location. After successful transmission, individuals are categorised as exposed, subsequently becoming infectious and capable of transmitting the infection to others at rate *α*. The force of infection includes the area of patch *j, A*_*j*_, which scales the intensity of local contacts. Thus, the likelihood of interacting with an infectious person is reduced in proportion to the size of the current patch. Once individuals enter the infectious stage, they either die from the disease at rate *δ*_*d*_ or enter stage *R* at rate *γ*. A list of the events, transitions, and rates that define the disease transmission model within each patch is in Table 1 and the Supplementary Information.

**Table 1.** Model parameters and estimates. Details in the Supplementary Information.

| Parameter | Estimate | Description |
|---|---|---|
| *β* | 0.334 | smallpox transmission rate (ℛ<sub>0</sub> ∼ 6) |
| *μ<sub>i</sub>* | various | rate of movement out of patch *i* |
| *λ* | 0.0160 | distance decay parameter |
| *σ<sub>ij</sub>* | various | probability of moving from patch *i* to *j* |
| *ρ* | 1/5 | return rate back to home patch |
| *γ* | 18.49 | mean duration of the infectious period (days) |
| *α* | 11.6 | mean duration of the incubation period (days) |
| *β<sub>n</sub>* | 40 | natural birth rate (births/1,000/day) |
| *δ<sub>n</sub>* | 40 | natural mortality rate (deaths/1,000/day) |
| *δ<sub>d</sub>* | 0.6 | disease mortality rate (∼ 60% of I) |

### 3.3 Parameter estimates

Natural birth and death rates vary among modern non-agropastoralist (‘hunter-gatherer’) groups [32, 33, 34]. L.R. Smith contended that Aboriginal populations in pre-European periods maintained an approximately constant population size and estimated the birth and death rates at 40 *×* 1000^*−*1^ yr^*−*1^ [35], which fits well within the estimated values for other modern non-agropastoralist groups [33, 32, 34]. Thus, we set the natural birth and death rates to 40 *×* 1000^*−*1^ yr^*−*1^ = 1.096 *×* 10^*−*4^ day^*−*1^. In the absence of disease, equal natural birth and death rates maintain population sizes that are approximately constant over time.

The disease-induced death rate (*δ*_*d*_) used in this modelling of 0.6 is consistent with the upper bound of case-fatality rates reported during the international eradication campaign[12] and are broadly consistent with the high case-fatality rates (43% to 55% ) recently calculated for epidemic smallpox in 18^th^-century Iceland using high-quality historical data [36]. Further modelling reported in Supplementary Information, Section 2.2 found that there is little effect on the duration and geographic spread. However, the total median deaths was found to increase linearly with respect to the probability of disease-related death *δ*_*d*_. Although variola virus has evolved over time, there is no clear evidence that historical strains from the mid-17^th^ Century onward differed substantially in their epidemiological characteristics from those observed in the second half of the 20^th^ Century (see Supplementary Information, Section 3). Using these data, we set the mean duration of the exposed and infectious stages at 11.6 and 18.49, respectively, both following gamma distributions (see Supplemental Information for more details). At the end of the infectious period, a proportion *δ*_*d*_ individuals die, while the remaining 1 *− δ*_*d*_ recover and acquire lifelong immunity.

We assumed each individual has a home patch, and dispersal between patch locations is modelled by two parameters. First, each individual leaves home patch *i* at an underlying rate *µ*_*i*_. Once an individual decides to move, she/he then decides what patch *j* to visit with probability *σ*_*ij*_ (signifying the origin and destination patches). We estimated the patch probability distributions for each origin patch using previously compiled data relating to likely directions of movement [29, 37]. Thus, we assigned each patch a probability given the destination patch. We incorporated a distance-decay parameter of *λ* = 0.016 km^*−*1^ to account for the reduced likelihood of movement between geographically distant groups (see Supplementary Information).

Historically, *R*_0_, the basic reproduction number for smallpox, has been estimated at between 3.5 and 6 [38]. Thus, we use this to estimate the transmission coefficient, *β*, which measures the probability of a successful exposure given contact with an infected person. Details are in Table 1 below.

## 4 Results

We investigated the duration and geographic spread following the introduction of a single exposed individual in the Sydney Basin. We also re-evaluated the death toll with a more dynamic disease mortality mechanism. For each parameter combination, we simulated 1000 epidemics with identical initial conditions. The rate of movement between patches was a major determinant of the geographic extent, intensity, and duration of the epidemic. Under a wide range of movement parameters, we found no evidence of an epidemic lasting *≥*23 years. This duration falls well short of the 40 years that elapsed between historical smallpox observations of early 1789 and 1829 (Fig. 4), and suggests the disease could not have been endemic. These findings were robust across 40 combinations of movement frequency and distance decay (Supplementary Information, Section 2 and Table S3).

**Figure 4.**
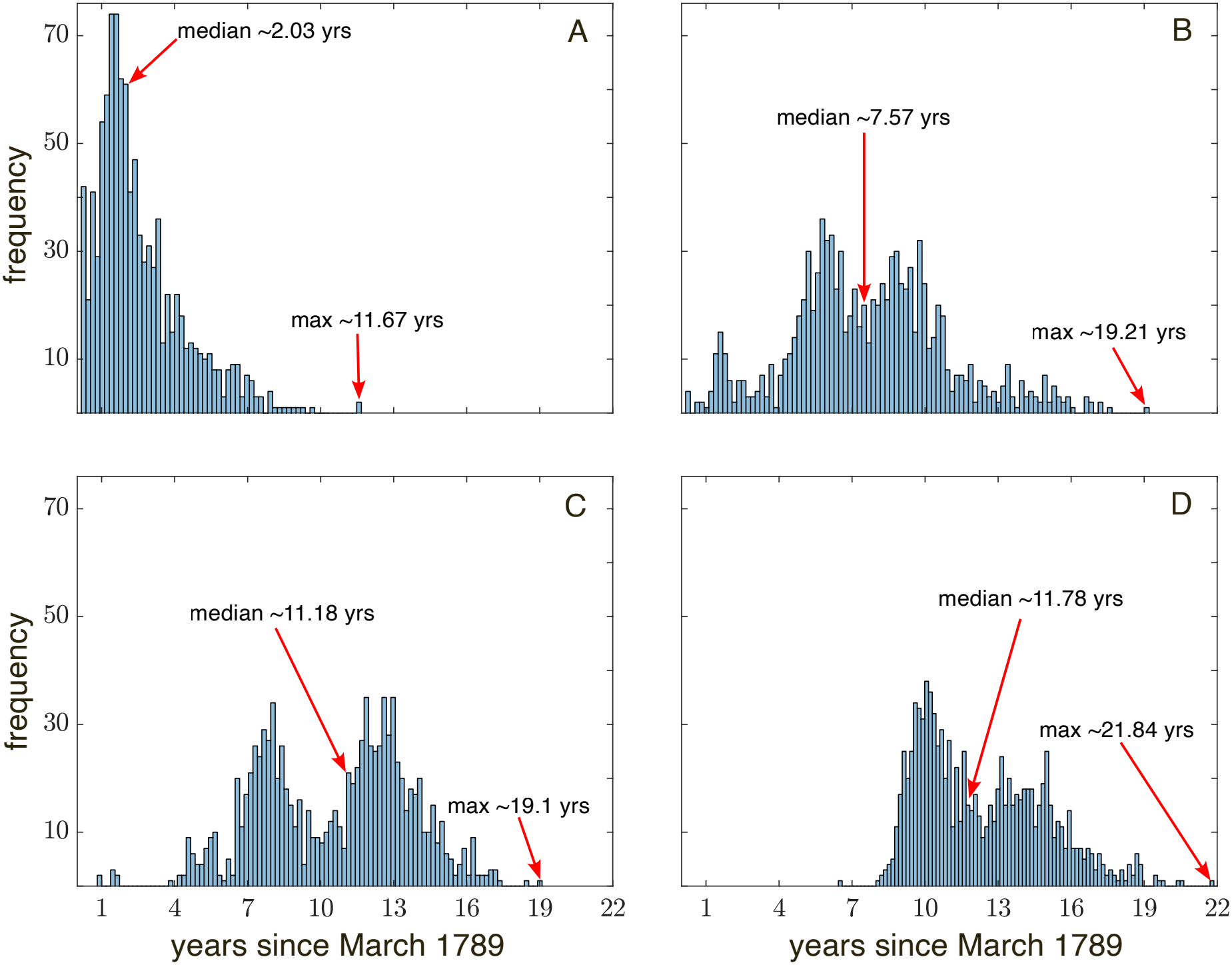
Distributions of simulated smallpox epidemic durations under four inter-group movement scenarios: (A) *a* = 4, *b* = 1, (B) *a* = 8, *b* = 1, (C) *a* = 12, *b* = 1, and (D) *a* = 26, *b* = 1. Each histogram shows the frequency distribution of epidemic durations following the introduction of a single exposed individual in the Sydney Basin in March 1789. Epidemic duration is defined as the time until no exposed or infectious individuals remain across all 592 patches. Red arrows indicate median and maximum duration for each scenario, expressed in years since introduction. Each distribution represents 1000 simulations for a fixed set of parameter values. Other parameters: *λ* = 0.0160, *δ*_*d*_ = 0.6.

### Was smallpox endemic in Australia?

To assess the potential for endemic persistence, we simulated epidemics across a range of movement scenarios between patches. The time to disease extinction is defined as

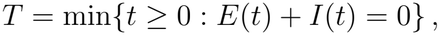

where *E*(*t*) and *I*(*t*) represent the total numbers of exposed and infectious individuals, respectively across all patches at time *t*. We define endemic persistence as the uninterrupted presence of infection, such that *E*(*t*) + *I*(*t*) *≥* 1 and *T > t* for all *t ≥* 0. Results are illustrated in Figures 4 and 5 below.

**Figure 5.**
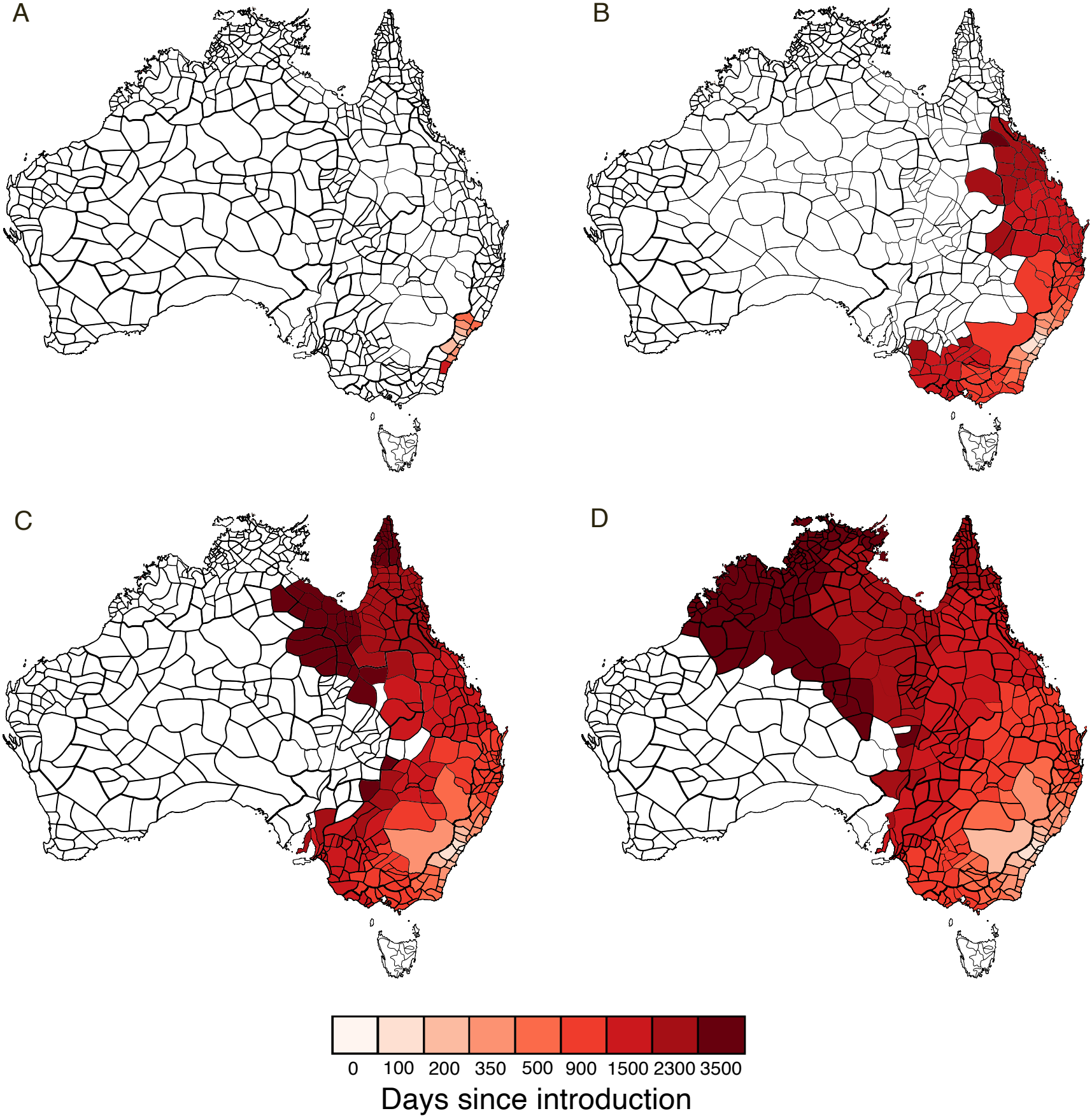
Simulated geographic spread of the 1789 smallpox epidemic under four inter-group movement scenarios: (A) *a* = 4, *b* = 1, (B) *a* = 8, *b* = 1, (C) *a* = 12, *b* = 1, and (D) *a* = 26, *b* = 1. Maps show the progression of infection across 592 Indigenous language-group patches following the introduction of a single exposed individual in the Sydney Basin in March 1789. Colours indicate the time at which each patch was first affected, measured in days since introduction, with darker colours representing later spread. White patches indicate regions not affected by the epidemic. Parameters are as in Fig. 4.

Figure 4 illustrates the distribution of *T* for simulated epidemics under four inter-group-movement scenarios. Scenarios in (A) and (B) represent the most likely frequency of movement between patches. We therefore expect the epidemic to last between 2 and 8 years, with an absolute maximum duration of 19.2 years. For completeness, we also considered two extreme scenarios in which individuals move more frequently between patches, shown in (C) and (D). Even under these extreme scenarios, the median duration did not reach 12 years, with an absolute maximum of *<* 22 years.

Using the median behaviour of the simulated epidemics, we mapped the most likely geographic spread of an epidemic originating in Sydney in 1789 (Figure 5).

In Figure 5A and Figure 5B, corresponding to the most likely frequency of inter-group movement, the epidemic is constrained largely to the south-eastern corner of the continent. Our results show that even under extreme movement frequencies (Fig. 5C and Fig. 5D), it would require *>* 9.5 years for the epidemic to reach the extreme north-western regions of the country.

## 5 Discussion

Our simulations indicate that smallpox was unlikely to have become endemic from the 1789 introduction. Under all parameter combinations, no simulation lasted 23 years, with the most likely duration between 2 and 8 years. Acknowledging the limitations of historical observations, the disease is only widely documented over a few months in mid-1789, with no reference in the following decade. Regardless, these results suggest that although the 1789 outbreak could have generated substantial regional mortality, the demographic and spatial structure of Australia could not have supported sustained endemic transmission.

This outcome arises primarily from the spatial dispersion of populations prior to colonial expansion. Endemic smallpox historically depended on large, densely settled populations that continually supplied susceptible individuals through births and migration. In contrast, Indigenous populations in late 18^th^-Century Australia were distributed across extensive geographic regions, and only congregated occasionally through trade, ceremony, diplomacy, and/or resource sharing. Under such conditions, epidemics can propagate across networks of groups for extended periods, but eventually fade out once susceptible individuals become depleted. The mortality and morbidity [12] of the disease within the Indigenous populations further limited the potential spread, with people unable to move large distances and/or intermix with large groups. There is also evidence that Indigenous people implemented disease control and quarantine measures, which over the potential length of the epidemic would have become increasingly well understood and applied [11].

If the initial epidemic began in 1789 and lasted about a decade, it could plausibly have persisted into the late 1790s or early 19^th^ Century in some regions of eastern Australia, particularly where mobility networks facilitated continued transmission. The 19^th^-Century epidemics reported in the 1830s therefore most likely represent a separate introduction of smallpox rather than the continuation of the original epidemic. Given the 30-year gap and large geographic distance between the epidemics of the 1830s and 1860s, it is also likely that the third major epidemic required an external introduction. However, this is a cautious interpretation because Indigenous and non-Indigenous populations and social structures were different, and increasingly clustered in the mid-19^th^ Century.

Our findings also suggest that because smallpox was not endemic, the disease was unlikely to be a contributing factor in Indigenous population decline between 1800 and 1830. This is important because it implies that other processes associated with colonial invasion — including frontier and structural violence [39, 40, 41, 42, 43, 44], displacement from traditional lands, disruption of socio-economic systems, introduced diseases other than smallpox [45, 46, 47, 48, 49, 3], and resource loss — played a comparatively greater role in demographic change during that period.

We acknowledge several limitations of our model and conclusions. Many epidemiological parameters for smallpox in the late 18^th^- and early to mid-19^th^-Century Australia remain uncertain, so the model necessarily relies on simplified representations of population structure and movement. Behavioural responses to epidemic disease, such as avoidance, quarantine, or changes in mobility patterns, are also difficult to represent explicitly. Oral history from the Dharawal people, further validated with observations from the 1830s [24, 11], suggests that such protocols were indeed adopted, but the extent of their application and effectiveness is poorly understood. Such responses could either slow transmission or accelerate epidemic fade-out. In addition, the spatial distribution and size of pre-colonial populations [13] remain subjects of ongoing debate, and different demographic assumptions could alter the quantitative details of the results. Within each patch, we assumed a well-mixed population in which each person has an equal chance of interacting with an infected individual. Also, language and cultural groups encompassed large areas within which individuals live in clusters. We attempted to mitigate this issue by incorporating a density-dependent force of infection. Thus, larger patches make it less likely for a successful transmission contact. With the exception of pregnant women, smallpox affected men and women equally [12]. There is some evidence that it affected young children and those *>* 40 years old more than the general population, but the mortality rates were not higher. Moreover, this was likely a small proportion of the full population. Nevertheless, the qualitative outcome — that smallpox is unlikely to remain endemic in a network of small, spatially dispersed populations — appears robust across the range of scenarios we examined.

## 6 Conclusion

The modelling results show early smallpox epidemics in Australia arose as a sequence of severe but ultimately transient epidemics rather than a persistent endemic disease. The 1789 outbreak represented a major regional catastrophe that was documented over several months, but whose effects could have unfolded over many years [2]. However, the demographic structure of Indigenous Australia would have limited its long-term persistence. The implementation of disease control documented in oral history and early colonial records also suggests active interventions by Indigenous communities. Later reports of smallpox in the 1830s and 1860s require renewed introduction of the virus rather than continued circulation from the original epidemic, but pose further questions about their origins, location, and methods of infection.

More broadly, our findings contribute to ongoing processes of truth-telling and reconciliation in Australia by helping to characterise the complex causes and consequences of Indigenous demographic decline following colonial invasion [13, 2]. Commonly, population collapse has been framed primarily through the lens of disease, which can obscure the broader impacts of frontier and structural violence [50, 51]. Frontier violence encompasses warfare, killings, and massacres, while structural violence includes forced removal from Country, societal fragmentation, assimilationist policies, constraints on and criminalisation of traditional food procurement (resulting in reduced return of food energy, food intake, and malnutrition), exploitative and forced labour, and negative health impacts [52]. Although disease undoubtedly caused profound mortality and social disruption, our results suggest that smallpox alone is unlikely to explain continuing population decline into the early 19^th^ Century. Instead, our model reinforces the need to consider the cumulative effects of disease and frontier and structural violence on long-established socio-economic, ceremonial systems, and lifeways. As such, our findings contribute to a more nuanced understanding of Australia’s colonial past, while also highlighting the resilience and adaptability of Indigenous communities during periods of extraordinary change.

### Ethics and Permissions

We obtained ethical approval for this study from the Flinders University Human Resources Ethics Committee before data extraction and analysis (ethical clearance no. 8389). Australian university Human Research Ethics Committees are appointed legal authorities under Commonwealth of Australia law to assess and approve research in accordance with the National Statement on Ethical Conduct in Human Research and are registered with the National Health and Medical Research Council of Australia. This authority includes responsibility for determining the ethical acceptability of research involving, or having implications for, Aboriginal and Torres Strait Islander peoples.

Consistent with the Australian Institute of Aboriginal and Torres Strait Islander Studies (AIATSIS) Code of Ethics for Aboriginal and Torres Islander Research principles of Indigenous self-determination, Indigenous leadership, impact and value, and sustainability and accountability, Aboriginal community representatives and Indigenous scholars identified the need for the project and contributed to its design, including refinement of research aims, ethical considerations, and dissemination pathways.

The author team includes both Indigenous and non-Indigenous researchers working across disciplines including ecology, mathematics, archaeology, history, epidemiology, and Indigenous studies. In addition to their scholarly contributions, Indigenous collaborators provided cultural and historical expertise and guidance on ethical engagement, while non-Indigenous authors recognise their position as researchers working within Australian academic institutions and the responsibilities associated with doing research on Indigenous histories.

## Data Availability

All data generated in this study and the associated model code are available from the corresponding author upon request. The data and code will be made publicly available in an online repository.

## Data availability

All relevant code and data for the analyses and results are available at https://github.com/mcnitschke/Smallpox-endemic.

## Acknowledgements

We acknowledge the sovereign Traditional Owners and custodians (First Nations) of the unceded lands, seas, and skies where we live and work, including Kaurna in Tarndanya/Adelaide (M.C.N., C.J.A.B., D.A.L.), Dharawal/Sydney (A.N.W., N.P., P.I.), Dharawal in Kamay/Botany Bay (K.B., S.D.I.), Kulin Nation in Naarm/Melbourne (B.G., I.J.M., L.R.), Yirrganydji and Gimuy Walubara Yidinji in Gimuy/Cairns (S.U., M.I.B.), Dharawal in Woolungah/Wollongong (F.S.), Whadjuk Noongar in Boorloo/Perth (A.P.), and Peramangk in Bukatila/Mount Lofty Ranges (C.J.A.B.). We also recognise the deep historical and cultural harm our truth-telling exposes, and we commiserate with all First Nations peoples of Australia.

## Author contributions

M.C.N. did the analysis and wrote the first draft of the paper, with contributions from C.J.A.B., A.N.W., S.U., S.D.I., N.P., L.R., I.J.M., D.A.L., and B.G. provided data. S.U., L.R., M.I.B., C.J.A.B., F.S., and I.J.M. obtained funding. All authors reviewed, edited, and provided contributions to the final manuscript.

## Use of Artificial intelligence (AI) tools

ChatGPT was used to prepare cartoon icons representing variola (smallpox) virus and an 1820s vaccination lancet based on supplied photographs in the public domain. No other AI tools were used in any other part of this research.

