## Supplementary Information for "Low likelihood smallpox became endemic in Australia following initial epidemic in 1789"

**3 Evolution of variola virus** **8**

**4 Additional figures** **10**

**5 Mathematical interpretation of distance decay** **11**

### 1 Model details

In this section, we discuss the model details and assumptions. The population is divided into $M$ spatial patches, with individuals classified as susceptible, exposed, infectious, or recovered. Individuals are tracked by both their home patch and their current location. Thus, $S_{ij}$ denotes the number of susceptible individuals whose home patch is $i$ and who are currently located in patch $j$. The same notation applies to the other compartments.

#### 1.1 Within-patch dynamics

Disease transmission depends on the number of susceptible and infectious individuals present in each patch. The total infectious population in patch $j$ is

$$I_j = \sum_{i=1}^{M} I_{ij}. \tag{1}$$

Exposure propensity for susceptible individuals from home patch $i$ currently located in patch $j$ is

$$\beta \frac{S_{ij} I_j}{A_j}, \tag{2}$$

where $\beta = 0.334$ is the transmission coefficient and $A_j$ is the area of patch $j$. New exposures are sampled from a Poisson distribution using adaptive time steps, with the number of new exposures bounded by the susceptible population. The events, transitions, and rates defining the within-patch dynamics are summarised in Table S1.

**Table S1:** Events, transitions, and rates that define the within-patch model. Only components of the state that change in a given transition are shown with all other components are fixed. $T_E$ and $T_I$ represent the exposed and infectious durations, respectively. The probability of disease-related death is $\delta_d$.

| Event | Transition | Rate/Timing |
| --- | --- | --- |
| exposure in patch $j$ | $S_{ij} \rightarrow S_{ij} - 1$, $E_{ij} \rightarrow E_{ij} + 1$ | $\beta S_{ij} I_j A_j^{-1}$ |
| infection in patch $j$ | $E_{ij} \rightarrow E_{ij} - 1$, $I_{ij} \rightarrow I_{ij} + 1$ | $T_E$ |
| recovery in patch $j$ | $I_{ij} \rightarrow I_{ij} - 1$, $R_{ij} \rightarrow R_{ij} + 1$ | $T_I$, $1 - \delta_d$ |
| disease death in patch $j$ | $I_{ij} \rightarrow I_{ij} - 1$, $D_{ij} \rightarrow D_{ij} + 1$ | $T_I$, $\delta_d$ |
| natural birth in patch $j$ | $S_{ij} \rightarrow S_{ij} + 1$ | $\beta_n (S_{ij} + R_{ij})$ |
| natural death of susceptible | $S_{ij} \rightarrow S_{ij} - 1$ | $\delta_n S_{ij}$ |
| natural death of recovered | $R_{ij} \rightarrow R_{ij} - 1$ | $\delta_n R_{ij}$ |

The exposed and infectious periods follow gamma distributions, rather than exponential distributions:

$$T_E \sim \text{Gamma}(40, 11.6/40), \qquad T_I \sim \text{Gamma}(18, 18.49/18), \tag{3}$$

where the second parameter is the scale. We modelled the exposed and infectious periods using Gamma distributions, with shape parameters estimated from the means and variances reported in [1] fitted from historical smallpox data [2]. The infectious period combines the fever and rash stages, giving mean durations of 11.6 and 18.49 days, respectively.

#### 1.2 Movement between patches

Individuals move between patches according to a daily departure probability $\mu_i$ and a destination probability $\sigma_{ij}$. The events and transitions defining movement between patches are summarised in Table S2. Only susceptible, exposed, and recovered individuals can move. Infectious individuals remain in their current location.

**Table S2:** Events, transitions, and rates that define the movement model. Only components of the state that change in a given transition are shown; all other components are fixed.

| Event | Transition | Rate |
| --- | --- | --- |
| susceptible movement from patch $i$ to $j$ | $S_{ii} \rightarrow S_{ii} - 1$, $S_{ij} \rightarrow S_{ij} + 1$ | $\mu_i \sigma_{ij} S_{ii}$ |
| susceptible return from patch $j$ to $i$ | $S_{ii} \rightarrow S_{ii} + 1$, $S_{ij} \rightarrow S_{ij} - 1$ | $\rho S_{ij}$ |
| exposed movement from patch $i$ to $j$ | $E_{ii} \rightarrow E_{ii} - 1$, $E_{ij} \rightarrow E_{ij} + 1$ | $\mu_i \sigma_{ij} E_{ii}$ |
| exposed return from patch $j$ to $i$ | $E_{ii} \rightarrow E_{ii} + 1$, $E_{ij} \rightarrow E_{ij} - 1$ | $\rho E_{ij}$ |
| recovered movement from patch $i$ to $j$ | $R_{ii} \rightarrow R_{ii} - 1$, $R_{ij} \rightarrow R_{ij} + 1$ | $\mu_i \sigma_{ij} R_{ii}$ |
| recovered return from patch $j$ to $i$ | $R_{ii} \rightarrow R_{ii} + 1$, $R_{ij} \rightarrow R_{ij} - 1$ | $\rho R_{ij}$ |

##### 1.2.1 Departure probability

The daily departure probability from home patch $i$ is

$$\mu_i = \left[ \frac{a}{365} \frac{(f_t \cdot \frac{N_i}{s})^{\nu}}{N_i} + \frac{b}{730} \frac{(f_c \cdot \frac{N_i}{s})^{\nu}}{N_i} \right] \frac{\sum_{j=1}^{M} Q_{ij} e^{-\lambda d_{ij}}}{\sum_{j=1}^{M} Q_{ij}}, \tag{4}$$

where $N_i$ is the initial population of patch $i$, $Q_{ij}$ is the baseline connectivity weight between patches $i$ and $j$, taken from the connectivity matrix $Q$ constructed in our previous study [3], and $d_{ij}$ is the great-circle distance between patch centroids in kilometers. The two terms $f_t$ and $f_c$ represent the fractions of households participating in trade and ceremonial activities between patches, respectively. The final factor adjusts departure probability according to distance-weighted connectivity. Parameters $a$ and $b$ represent the average frequency of trade and ceremonial gatherings, respectively, over periods of one and two years.

Departure probabilities are calculated from the initial population distribution and remain constant throughout each simulation.

##### 1.2.2 Destination selection

Individuals departing from patch $i$ select their destination according to the weights

$$W_{ij} = \left\{ \begin{array}{ll} Q_{ij} e^{-\lambda d_{ij}} & Q_{ij} \neq 0 \\ \epsilon P_j & Q_{ij} = 0, i \neq j \\ 0 & Q_{ij} = 0, i = j \end{array} \right. \tag{5}$$

where $P_j$ is the destination preference weight and $\varepsilon = 0.01$ allows movement between otherwise unconnected patches. This condition restricts this additional component to pairs with $Q_{ij} = 0$ and $i \neq j$.

The weights are normalised to obtain destination probabilities:

$$\sigma_{ij} = \frac{W_{ij}}{\sum_{k=1}^{M} W_{ik}}. \tag{6}$$

Thus, destinations are selected according to their connectivity weights and geographical distances, with an additional preference-weighted movement component between unconnected patches.

We set the distance-decay parameter to $\lambda = 0.0160$ $\text{km}^{-1}$ to reflect plausible distances travelled between Aboriginal language and cultural groups prior to European colonisation. This value corresponds to a characteristic decay distance of $62.5$ km (the distance at which connectivity falls to $\sim 37\%$ of the initial value) and, assuming an idealised uniform spatial distribution of equally weighted destinations in two dimensions, an expected travel distance of $2/\lambda = 125$ km (see Section 5 for details). Historical and ethnographic accounts document inter-group journeys of comparable or greater distances for trade, ceremonial gatherings, and the maintenance of kinship networks [4, 5]. The chosen value therefore favours movement between geographically proximate groups without precluding longer-distance journeys. Given the uncertainty in historical mobility patterns, we examined the sensitivity of model outcomes to alternative values of $\lambda$ in Section 2.1.

For each mobile compartment $C \in \{S, E, R\}$, departures from home patch $i$ are sampled as

$$L_i^C \sim \text{Binomial}(C_{ii}, \mu_i). \tag{7}$$

The departing individuals are then distributed among destinations using a multinomial distribution:

$$(L_{i1}^C, \ldots, L_{iM}^C) \sim \text{Multinomial}(L_i^C; \sigma_{i1}, \ldots, \sigma_{iM}). \tag{8}$$

##### 1.2.3 Return movement

Individuals away from home return directly to their home patch each day with probability $\rho = 0.2$, corresponding to an average visit of 5 days [3]. For each mobile compartment, the number returning from patch $j$ to home patch $i$ is

$$R_{ij}^C \sim \text{Binomial}(C_{ij}, \rho), \qquad j \neq i. \tag{9}$$

Return movement is independent of distance. Conditional on remaining in a mobile compartment, the duration of a visit follows a geometric distribution with mean $5$ days.

Individuals cannot move directly between two patches that are not their home patch. They must return home before departing again. Returning individuals cannot depart again during the same daily movement step. Also, individuals who become infectious while away from home remain at that location.

##### 1.2.4 Simulation procedure

Each daily simulation step consists of movement, exposure, disease progression, and demographic events, in that order. Exposure events are simulated using adaptive tau-leaping, while movement, disease progression, births, and deaths are sampled using binomial or multinomial distributions (described above).

Initially, individuals are susceptible and located in their respective home patches, with one additional exposed individual introduced in patch 518, which contains the Sydney Basin. Each realisation terminates when no exposed or infectious individuals remain, or when the maximum simulation duration (set to $T = 25,000$) is reached.

### 2 Sensitivity analysis

In this section, we analyse the behaviour of the model due to various parameter combinations. We placed special emphasis on how simulated epidemics behave for different movement scenarios we considered in the main text. We varied both the average number of inter-patch visits per year, defined by $a$ and $b$, and the rate at which visit distance decays, $\lambda$. In the following subsections, we show how this affects the model outcomes. We have included analysis for both the effect of movement and the choice of disease mortality rate. Movement has the biggest effect, but under no realistic scenarios or parameter values did smallpox become endemic. A numerical summary of the simulations across the range of movement parameters considered is provided in Table S3.

#### 2.1 Movement decay rate

##### 2.1.1 Epidemic duration

Figure S1 illustrates the effect of the $\lambda$ decay rate on both the median and maximum duration of simulated epidemics for four different between-patch movement scenarios. In each scenario, the median duration was $<$ 14 years, with the most realistic scenarios ($a = 4$ and $a = 8$, with $\lambda = 0.0160$) both $<$ 8 years. Even when we consider the maximum outliers in all simulations, no scenario lasted 23 years. These durations are $<$ the 40 years that elapsed between the first and second recorded epidemics in Australia.

**Figure S1:** Epidemic duration. For four different between-patch movement scenarios, we recorded both the (a) median and (b) maximum durations. Colours represent each of the four movement scenarios: $a = 4$, $a = 8$, $a = 12$, and $a = 26$, with $b = 1$ for each. We repeated all scenarios 1000 times. Other parameters as in the main text.

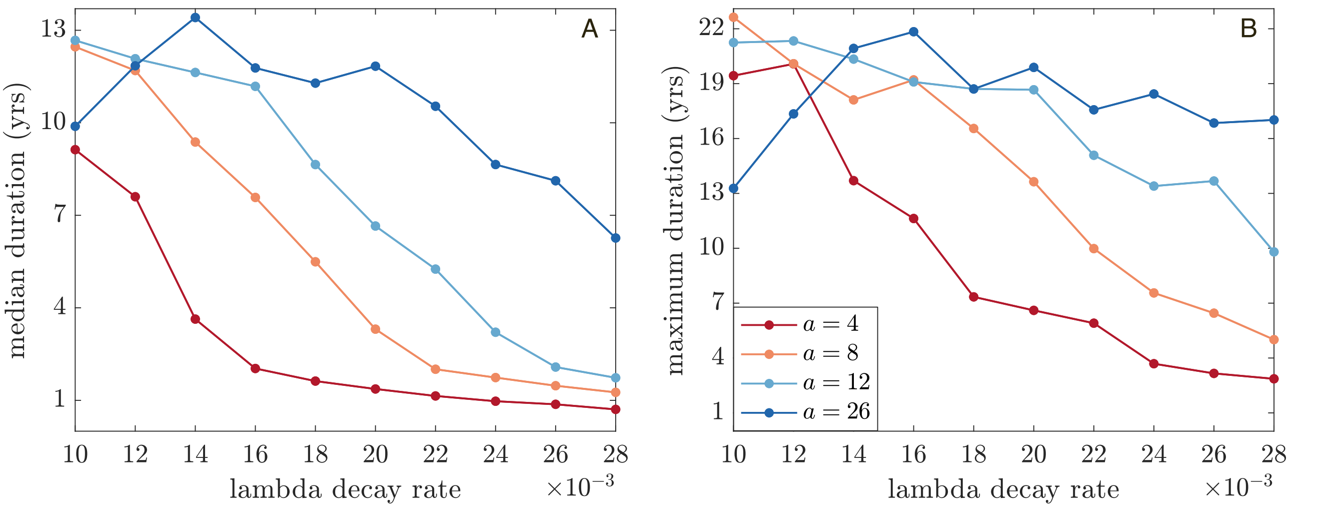

##### 2.1.2 Geographic spread

Figure S2 shows the effect of $\lambda$ decay rate on the geographic spread of the disease. As individuals move longer distances more regularly, the total number of patches that include $\geq 1$

infectious individual increases. If $\lambda$ is low, smallpox was likely widespread. Figure S2b illustrates the median total number of patches that were simultaneously affected. For large values of $a$ and low $\lambda$, the disease could have spread rapidly across the country and likely caused massive disruption and displacement.

**Figure S2:** Geographic spread. For four different between-patch movement scenarios, we recorded (A) the median total patches affected and (B) the median concurrent patches affected over the course of full epidemics. Colours represent each of the four movement scenarios: $a = 4$, $a = 8$, $a = 12$, and $a = 26$ with $b = 1$ for each. All scenarios were repeated 1000 times. Other parameters as in the main text.

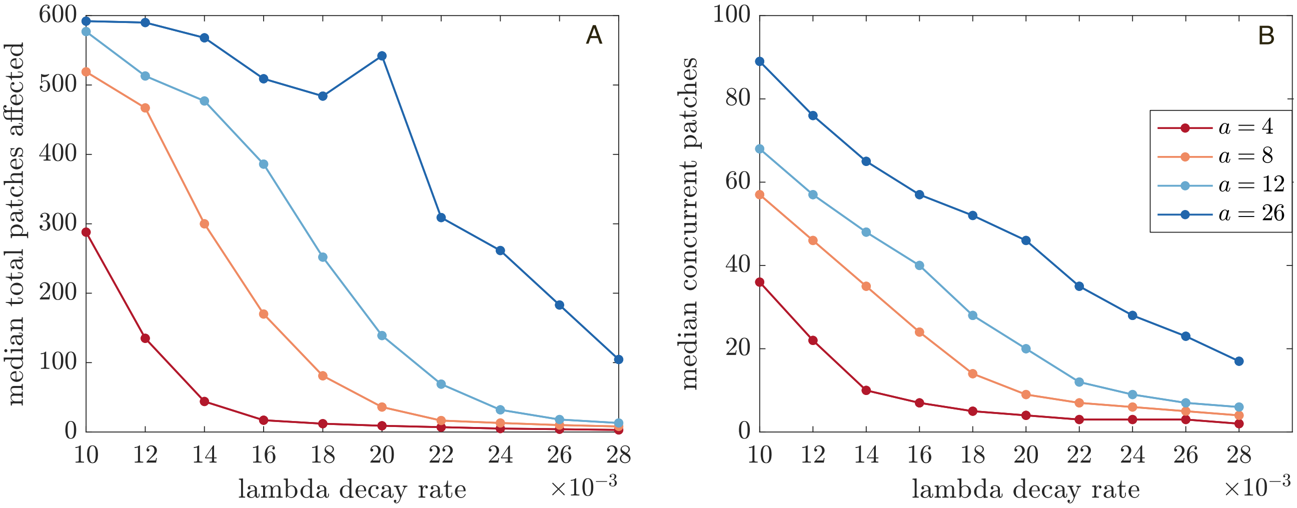

##### 2.1.3 Total deaths

Figure S3 shows the effect of $\lambda$ on the number of total deaths that the model predicts. As the disease spreads farther, it affects more individuals and leads to more total deaths. Even with more realistic values of $\lambda = 0.0160$ and $a \in [4, 8]$, this disease likely caused mass deaths.

**Figure S3:** Total deaths due to disease. Both the (A) median and (B) maximum total deaths are shown for the four movement scenarios discussed in the main text. In each simulation, $\delta_d = 0.6$.

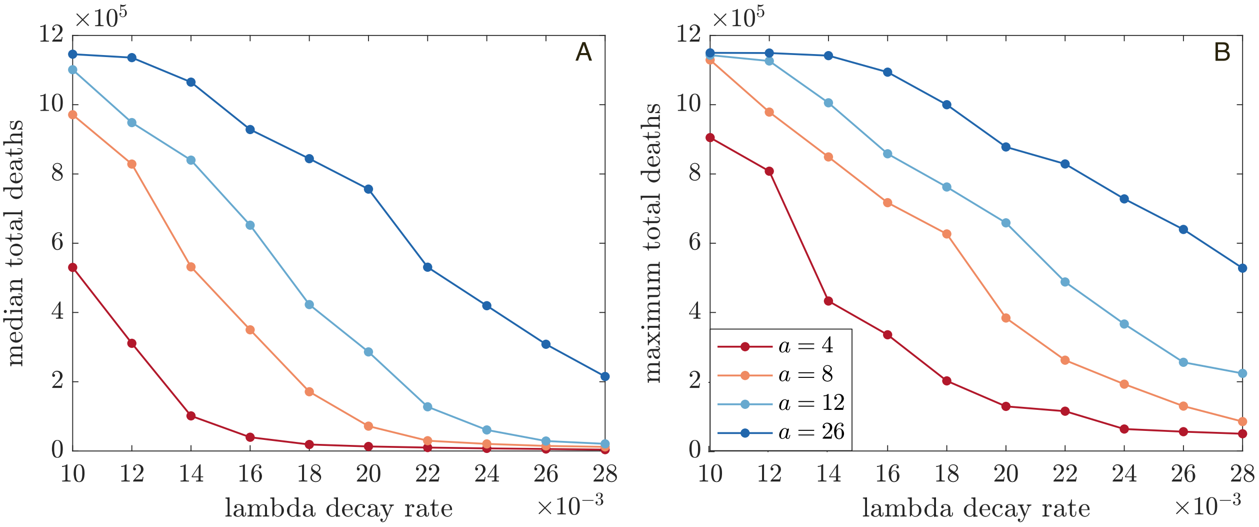

#### 2.2 Disease mortality rate

In this section, we show how the epidemic dynamics are affected by the choice of $\delta_d$. There is little effect on the duration (Figure S4) and geographic spread (Figure S5). However, total median deaths increase linearly with respect to the probability of disease-related death $\delta_d$ (Figure S6).

##### 2.2.1 Epidemic duration

**Figure S4:** Total duration of disease. Both the (A) median and (B) maximum epidemic durations are shown for the four movement scenarios discussed in the main text.

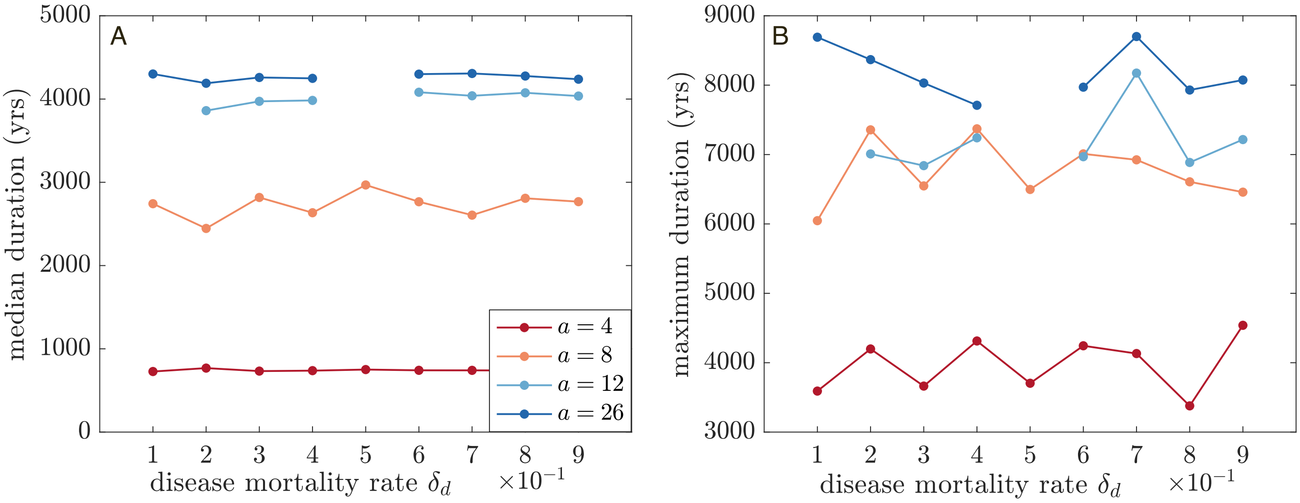

##### 2.2.2 Geographic spread

**Figure S5:** Geographic spread of the disease. (A) The median total number of patches and (B) the median concurrent number of patches for epidemics in one of the four of the movement scenarios discussed in the main text.

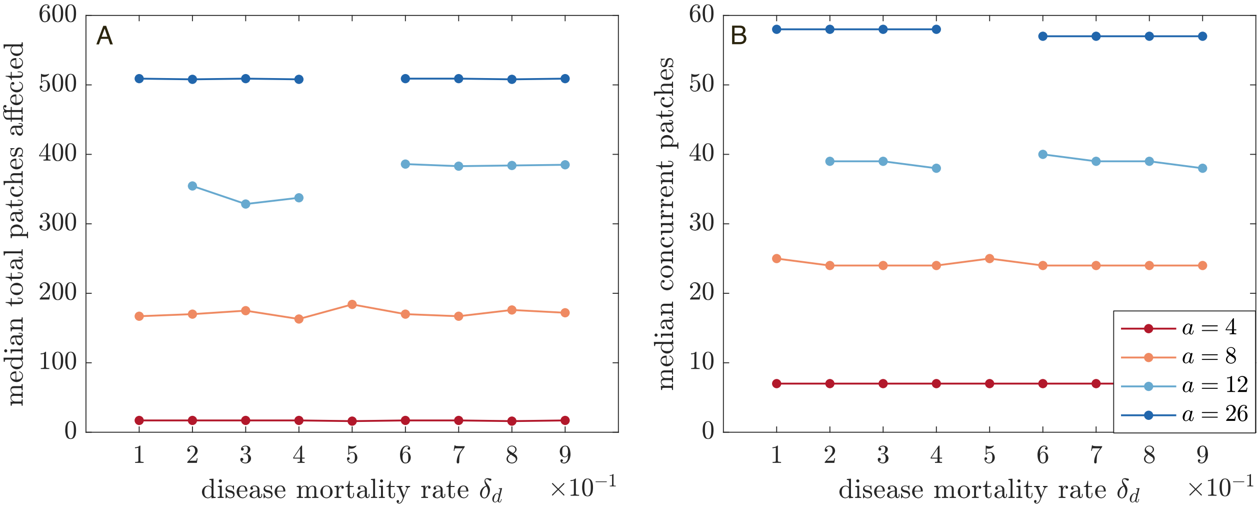

##### 2.2.3 Total deaths

**Figure S6:** Total deaths due to disease. Both the (A) median and (B) maximum total deaths are shown for the four movement scenarios discussed in the main text.

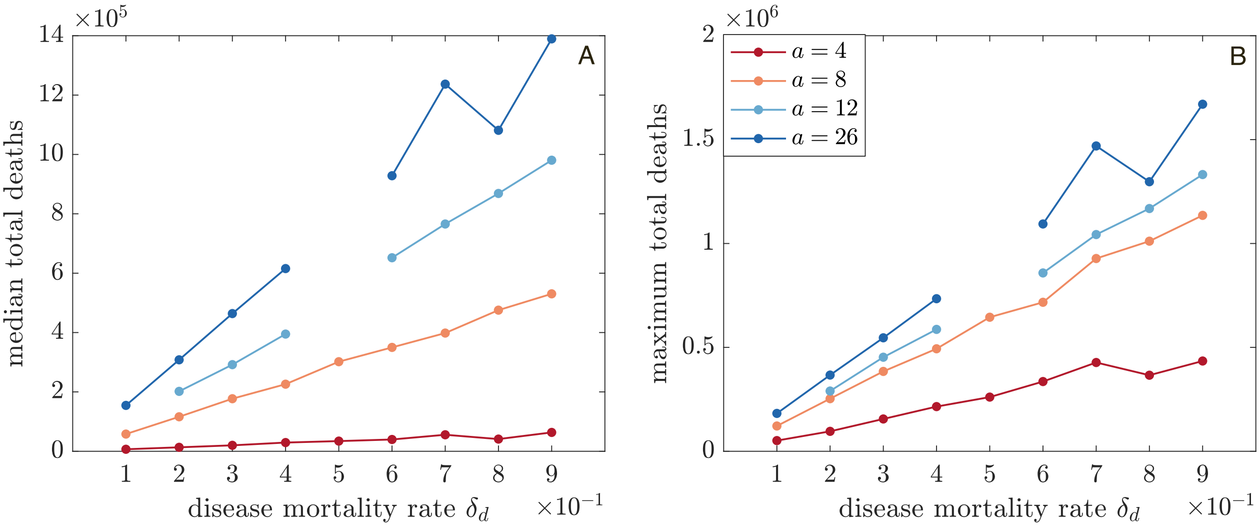

### 3 Evolution of variola virus

The variola virus (VARV) that causes smallpox has evolved, with genomic evidence revealing considerable historical diversity. A 2020 study [6] identified a now-extinct lineage circulating during the Viking Age, demonstrating substantial evolutionary changes in viral gene content (see Figure S8 for a genomic comparison to the other historical lineages). However, Duggan et al. [7] found that a $17^{th}$ century VARV genome shared the same general pattern of gene desegregation as $20^{th}$ century strains, but Ferrari et al. [8] demonstrated strong conservation of genomic organisation in an $18^{th}$-century specimen. Although these studies establish that VARV underwent genetic diversification, they do not demonstrate corresponding changes in transmissibility, virulence, or mortality between the $18^{th}$ and $20^{th}$ centuries. In the absence of reliable epidemiological estimates for historical strains, we use observations from the 1960s and 1970s to parametrise our model. These provide a reasonable historical approximation rather than an exact reconstruction of earlier disease characteristics.

Figure S7 illustrates the relevant history of variola virus. The samples analysed in two recent studies — one of a Romanian child dates from $\sim 1654$ [7], and the other from an English sample dated $\sim 1776$ [8] — are shown in the phylogenic tree. Both samples are likely related to the strain released in Sydney at the beginning of 1789. However, the $18^{th}$ century English specimen is the most relevant, which was a close genomic match to the strains analysed in the 1960s and 1970s.

**Figure S7:** Evolutionary history of variola virus. A time-scaled phylogenic tree showing the evolutionary relationships among historical and $20^{th}$ century variola virus strains, including the two principal genetic lineages. Recent samples analysed in [7] $\sim 1654$ and [8] $\sim 1776$ are shown in the tree along with a marker representing 1789. All final strains were analysed in the second half of the $20^{th}$ century. Adapted from [8].

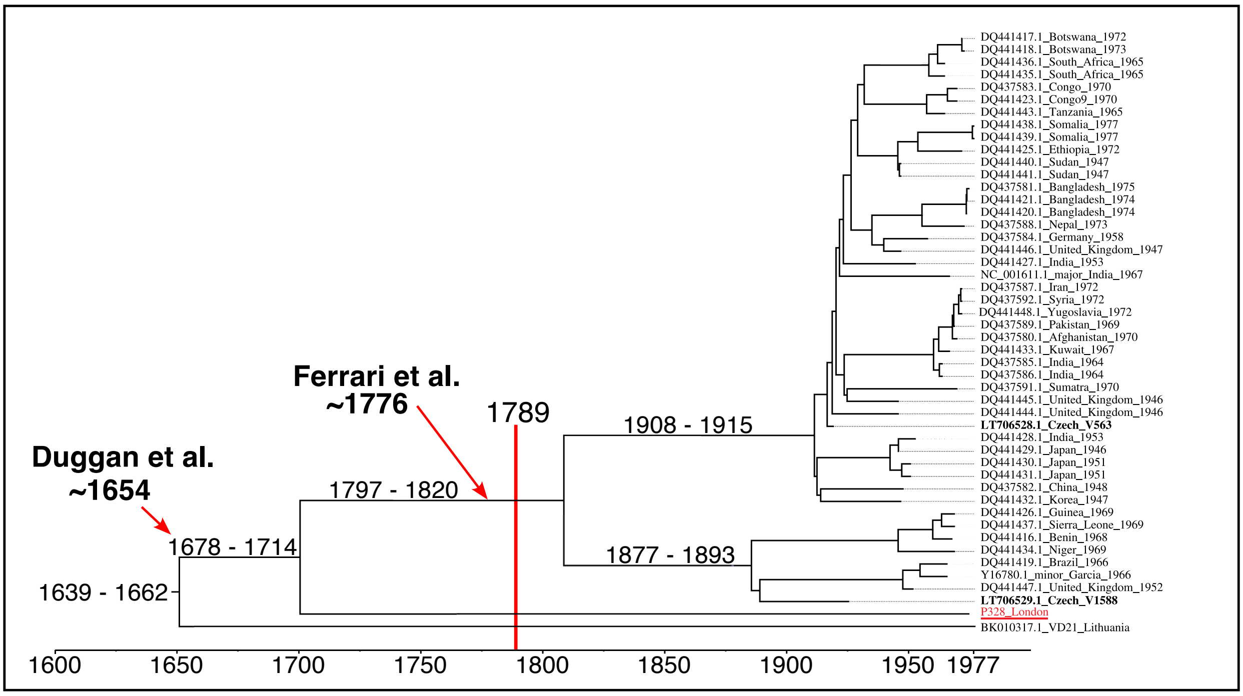

Figure S8 demonstrates the genomic similarity of the strains from $\sim 1654$ and those from the latter half of the $20^{th}$ century. The last two rows represent the genomic signature of the 1654 sample and modern samples from the 1960s and 1970s. Both strains are almost identical with all of the same genes activated.

**Figure S8:** Genomic analysis of several historical strains of variola virus. Rows correspond to various strains of the virus and columns with circles represent specific genes. The relevant strains are labelled in red including Duggan et al. [7] and the modern variant. Except for a few colours representing the mechanism of activation, they have identical genes activated. Adapted from [6].

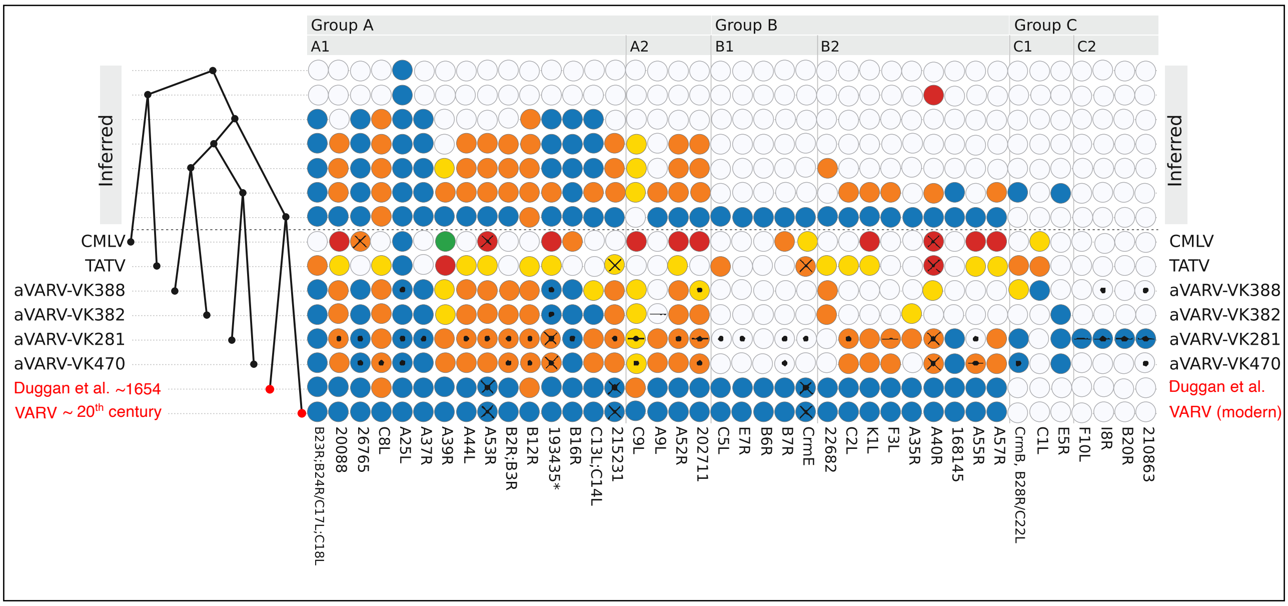

### 4 Additional figures

In this section, we include a comparison of the final sizes of typical epidemics we discuss in the main text. Figure S9 illustrates the median total daily infections for 4 scenarios. As the frequency of regular interactions between language groups increases, the median epidemic becomes more severe, with a longer total duration. In all four scenarios, the median number of infectious individuals declines to zero within approximately 11 years.

**Figure S9:** Final size of epidemics. Median daily total infections for each of four simulated epidemics corresponding to four distinct, intergroup movement scenarios discussed in the main text. In each case, $b = 1$.

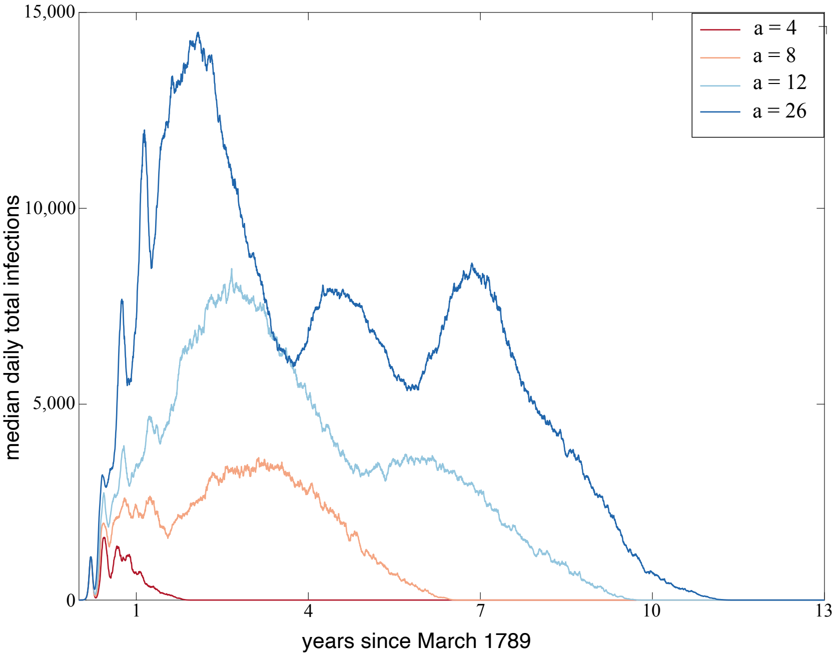

### 5 Mathematical interpretation of distance decay

The characteristic decay distance, $1/\lambda$, is the distance at which the exponential weighting factor decreases to $e^{-1}$ of its initial value, since

$$e^{-\lambda(1/\lambda)} = e^{-1} \approx 0.368\,.$$

Thus, the distance $1/\lambda$ is the distance at which connectivity falls to $\sim 37\%$ of its initial value.

Assuming uniform spatial distribution of equally weighted destinations in two dimensions, the number of potential destinations within an annulus of radius $r$ and width $dr$ is proportional to $2\pi r dr$. Thus, the probability density of travel distances is

$$
\begin{aligned}
p(r) &= \frac{2\pi r e^{-\lambda r}}{\displaystyle\int_0^\infty 2\pi x e^{-\lambda x}\,\mathrm{d}x} \\
&= \lambda^2 r e^{-\lambda r}\,.
\end{aligned}
$$

Thus, the expected one-way travel distance $D$, conditional on leaving the patch, is

$$
\begin{aligned}
\mathbb{E}[D] &= \int_0^\infty r p(r) dr \\
&= \lambda^2 \int_0^\infty r^2 e^{-\lambda r} dr \\
&= \lambda^2 \frac{2}{\lambda^3} \\
&= \frac{2}{\lambda}.
\end{aligned}
$$

| $\lambda$ | Med. duration | Max. duration | Med. deaths | Max. deaths | Med. peak $I$ | Max. peak $I$ | Med. patches | Max. patches | Med. active patches |
|---|---|---|---|---|---|---|---|---|---|
| $\mathbf{a = 8}$ | | | | | | | | | |
| .010 | 4549.5 | 8260 | 971062 | 1129164 | 33021 | 59433 | 519 | 574 | 57 |
| .012 | 4268.5 | 7333 | 828558.5 | 978667 | 31561 | 57322 | 467 | 520 | 46 |
| .014 | 3422 | 6611 | 531689.5 | 849150 | 30626 | 55875 | 300 | 469 | 35 |
| .016 | 2166.5 | 7010 | 349943.5 | 717089 | 28613 | 54522 | 170 | 420 | 24 |
| .018 | 2005 | 6040 | 171124 | 626808 | 26360 | 53307 | 81 | 358 | 14 |
| .020 | 1207.5 | 4928 | 71810.5 | 384086 | 24093 | 42397 | 36 | 215 | 9 |
| .022 | 733 | 3643 | 29674 | 262225 | 5953.5 | 50678 | 16.5 | 129 | 7 |
| .024 | 634.5 | 2759 | 20449 | 193030 | 4620 | 31239 | 13 | 83 | 6 |
| .026 | 538 | 2355 | 14637.5 | 129644 | 4352.5 | 31234 | 10 | 57 | 5 |
| .028 | 459.5 | 1827 | 11874.5 | 84949 | 3278.5 | 29566 | 8 | 38 | 4 |
| $\mathbf{a = 4}$ | | | | | | | | | |
| .010 | 3332 | 7094 | 530141.5 | 905011 | 30327 | 58545 | 288 | 464 | 26 |
| .012 | 2775 | 7329 | 314950.5 | 807959 | 28362 | 54285 | 135 | 420 | 22 |
| .014 | 1336.5 | 4999 | 101420.5 | 433077 | 26640 | 54855 | 44 | 222 | 10 |
| .016 | 742 | 4244 | 39714.5 | 335609 | 6626.5 | 45501 | 17 | 156 | 7 |
| .018 | 593 | 3660 | 18274.5 | 202491 | 4575.5 | 52990 | 12 | 85 | 5 |
| .020 | 499.5 | 2411 | 13097.5 | 128861 | 4103.5 | 32942 | 9 | 55 | 4 |
| .022 | 417 | 2155 | 9946.5 | 114914 | 3019.5 | 30336 | 7 | 46 | 3 |
| .024 | 354.5 | 1346 | 7521.5 | 63463 | 2649.5 | 29126 | 5 | 22 | 3 |
| .026 | 318 | 1153 | 5790 | 55780 | 2282 | 28600 | 4 | 19 | 3 |
| .028 | 258 | 1045 | 3872 | 49104 | 2075.5 | 27843 | 3 | 15 | 2 |
| $\mathbf{a = 12}$ | | | | | | | | | |
| .010 | 4625.5 | 7755 | 1101041.5 | 1143091 | 34656 | 71949 | 577 | 587 | 68 |
| .012 | 4408.5 | 7787 | 948309.5 | 1126715 | 32927 | 58297 | 513 | 578 | 57 |
| .014 | 4245.5 | 7425 | 839901 | 1005466 | 31965 | 57210 | 470 | 530 | 48 |
| .016 | 4081.5 | 6969 | 652000 | 858261 | 30927 | 55735 | 386 | 489 | 40 |
| .018 | 3155.5 | 6830 | 423811 | 762372 | 29133 | 55194 | 252 | 436 | 28 |
| .020 | 2428 | 6813 | 206161.5 | 658859 | 27057 | 55179 | 139 | 396 | 20 |
| .022 | 1918 | 5506 | 127643.5 | 488125 | 24570 | 55647 | 69 | 299 | 12 |
| .024 | 1171 | 4891 | 60885.5 | 360701 | 7798 | 51794 | 32 | 219 | 9 |
| .026 | 759 | 4992 | 28904 | 256159 | 5265 | 49624 | 18 | 163 | 7 |
| .028 | 632 | 3578 | 20705.5 | 224068 | 4638.5 | 31915 | 13 | 101 | 6 |
| $\mathbf{a = 26}$ | | | | | | | | | |
| .010 | 3608.5 | 4846 | 1145883.5 | 1149743 | 38687 | 65412 | 592 | 592 | 81 |
| .012 | 4321.5 | 6332 | 1135943 | 1149205 | 35846 | 61611 | 590 | 592 | 76 |
| .014 | 4896 | 7638 | 1065137.5 | 1141204 | 34162 | 58286 | 568 | 598 | 65 |
| .016 | 4299 | 7971 | 928296 | 1093950 | 32911 | 56862 | 569 | 574 | 57 |
| .018 | 4119.5 | 6828 | 844118.5 | 999961 | 32259 | 57084 | 484 | 537 | 52 |
| .020 | 4320 | 7259 | 756238.5 | 872966 | 31300 | 56850 | 452 | 507 | 46 |
| .022 | 3846 | 6413 | 530764 | 828921 | 32081 | 56098 | 309 | 464 | 35 |
| .024 | 3156 | 6729 | 419586 | 728039 | 28415 | 57014 | 261.5 | 434 | 28 |
| .026 | 2964 | 6149 | 305260.5 | 639795 | 26924 | 57275 | 183 | 394 | 23 |
| .028 | 2286.5 | 6211 | 215137.5 | 527932 | 25579 | 50646 | 104.5 | 359 | 17 |

**Table S3:** Summary of simulations by $a$ and $\lambda$.
